# Towards improved management of multimorbidity: Bayesian clustering of health record data using an informed prior

**DOI:** 10.64898/2026.12.18.26370832

**Authors:** H. C. Donker, D. Neijzen, C. S. van der Hilst, T. J.-J. Hoogstins, P. Jeurissen, M. F. C. de Jong, M. J. A. van Leusen, B. C. van Munster, G. A. Lunter

## Abstract

Multimorbidity, defined as the presence of more than one chronic condition in an individual, is becoming increasingly prevalent and accounts for the majority of healthcare expenditures. One strategy to improve care and control costs is to identify coherent subgroups within this population in local healthcare settings that present specific opportunities for streamlined care, and to adjust care processes accordingly. Previous studies have consistently identified six multimorbidity clusters, but direct application of these clusters is challenging because differences in population characteristics, admission procedures, and healthcare organization across localities require cluster definitions and assignments to be adapted to the local context. However, existing methods for clustering real-world healthcare data cannot accommodate large datasets while also incorporating prior information.

Here we develop a Bayesian belief network that represents previous findings in a weak prior. In addition to improving results this aids interpretation of the findings. To enable inference on a retrospective cross-sectional data set of 415,049 records across 35,718 adult multimorbidity patients, we introduce a fixed-form amortized variational inference algorithm to train the belief networks.

Independent runs showed replicable clustering (silhouette score 0.59, Jensen-Shannon probability distance) and good predictive performance on a 50:50 within-patient hold-out split (test perplexity 1.0680), while remaining stable even at small sample sizes (*m* ≥ 16) where uninformative baselines overfit.

The resulting multimorbidity clusters were interpretable and showed expected associations with age, sex, and body-mass index. The method enables replicable and interpretable clustering of multimorbidity phenotypes from large real-world hospital administration data, a first step towards improved and streamlined care for multimorbidity patients.

**Author summary:** Unlike most off-the-shelf clustering algorithms, belief networks extract patterns accompanied by uncertainty margins and provide a tunable knob that allows researchers to dial between strong reliance on prior scientific evidence and fully data-driven discovery. These models learn parsimonious sum-of-parts representations from non-negative data that are easy to inspect, offering a ‘glass box’ alternative to deep-learning-based black boxes across multiple modalities, providing explainability which is key for adoption in clinical practice. Finally, we overcome the computational bottlenecks of slow sequential, sampling-based Bayesian inference using a fast parallelizable variational inference optimization approach, and utilize a neural inference network that obviates the need for re-training when assigning new, unseen patients to clusters.

## Introduction

Unsupervised learning in general, and clustering in particular, continues to be a cornerstone of medicine that enables applications ranging from disease subtype discovery and cancer mutation aetiology quantification to patient subtyping for use in routine patient care [1–7]. This is especially pertinent in the context of multimorbidity—the presence of more than one chronic condition—which poses a challenge to healthcare systems due to the large associated financial costs and the inadequacy of current treatment guidelines which are centered around individual diseases [8–10]. However, extracting actionable insights (e.g., to help prioritize patients in need for care de-fragmentation) remains difficult due to heterogeneity and difficulties in replication [11–16].

When selecting a clustering algorithm, researchers must choose along three main axes of variation: (i) cluster assignment (hard versus soft), (ii) data type (continuous versus discrete/counts), and (iii) statistical framework (frequentist versus Bayesian). We argue that Bayesian soft clustering represents a unifying framework whereby hard and frequentist variants can be recovered as limiting cases. Furthermore, while we focus on discrete observations here, the discreteness assumption can be relaxed through appropriate link functions to extend to continuous data (see Sec. Related work). Furthermore, a position paper by Papamarkou *et al*. [17] notes that both uncertainty and the inclusion of scientific data in models have been largely overlooked in the artificial intelligence (AI) community and demand attention.

Belief networks have emerged as a potential solution to address these unmet needs [18–22]. Generalizing non-negative matrix factorization, these fully generative models probabilistically decompose observations into sum-of-parts representations [23]. Key characteristics that make belief networks attractive for healthcare applications are (i) there are multiple levels of uncertainty to model overdispersed observations, (ii) uncertainty can be rigorously quantified in all parts of the network, (iii) models learn a hierarchy from coarse (top of the network) to fine grained (close to the observations), and (iv) sparsity promoting prior probability distributions make the parameters relatively easy to interpret. Further, depending on the form of inference, missing observations, a common problem in healthcare data, can be directly taken into account without recourse to imputation, thanks to the fully generative model structure. In this work, we extend the multinomial belief network of Donker *et al*. [22] in three key ways. First, we enable the ingestion of multiple sets of count or binary variables. For example, multi-omics read counts, questionnaires, or individual chronic disease indicators (each modeled by its own multinomial distribution). Second, we derive a scalable and parallelizable fixed-form amortized variational inference procedure for this model to replace the existing and slow sequential (namely, Markov chain Monte Carlo) inference procedures. Finally, we go beyond fully data-driven cluster analysis by the inclusion of prior scientific evidence from a systematic review into the model’s prior probability distribution. To our knowledge this is new in the multimorbidity literature.

## Related work

Belief networks are a well-established and highly influential approach to modeling bits of information, that is, Bernoulli observations [24, 25]. More recently, Poisson count-based variations generalized this approach to broader classes of discrete variables [19, 26]. An important step was the introduction of gamma belief networks by Zhou *et al*. [18] who also introduced link functions to truncate Poisson counts to Bernoulli observations and relax the discreteness assumption to model non-negative real observations. A recent work complemented these approaches with augmentations for the multinomial to include ranked (i.e., ordinal) and non-negative continuous data [27].

Conceptually, gamma belief networks can be thought of as hierarchical Bayesian models that decompose the data into a number of profiles, with each patient/record being softly clustered on these profiles [18]. In this spirit, a multinomial counterpart to the gamma belief network was developed by Donker *et al*. [22] which generalizes latent Dirichlet allocation (LDA) [28] to multiple layers. As these models are Bayesian, model training entails finding the (intractable) posterior distributions *p*(**Θ**|***X***_train_) of the parameters **Θ** given the training set ***X***_train_. Traditionally, this was done using Gibbs sampling, a Markov chain Monte Carlo (MCMC)-based approach that approximates the posterior using samples from the distribution [18, 19, 22, 26, 29]. In this particle-based approach, parameters are sequentially updated conditional on all other parameters. However, this becomes impractical for large data sets, and variational inference (VI) [30] is increasingly recognized as a computationally attractive alternative to approximate the posterior distribution, allowing training to scale to large datasets [20, 21]. Asuncion *et al*. [31] made the surprising discovery that several inference algorithms for LDA (namely, collapsed Gibbs sampling, VI, and maximum *a posteriori* estimation) turn out to be equivalent up to a slight difference in smoothing.

Motivated by these observations, this work generalizes the multinomial belief network of Donker *et al*. [22] to more than one multinomial, restricted to a one-layer network, uses fixed-form variational inference for training, and includes an amortization neural network for test-time inference. Essentially, we generalize LDA to multiple multinomials as in Erosheva *et al*. [32], Lu *et al*. [29], and Donker *et al*. [33], but with additional prior distributions on the hyperparameters of the hidden units as in Teh *et al*. [34] and Donker *et al*. [22]. Further, we take advantage of the implicit reparameterization trick of Figurnov *et al*. [35] to relax the Weibull approximation taken elsewhere [20, 21].

## Materials and methods

### Background variational inference

To be self-contained, we provide a brief introduction to variational inference. In Bayesian inference, we treat the parameters of the model **Θ** as unknown latent states with the uncertainty characterized by *a priori* probability distribution *p*(**Θ**). Given a specification of how the parameters relate to the data, *p*(***X***_train_|**Θ**), we aim to use the training set ***X***_train_ to infer *p*(**Θ**|***X***_train_) = *p*(***X***_train_, **Θ**)*/p*(***X***_train_). Exact inference is generally intractable, and two main paradigms of approximate inference are based on sampling (Monte Carlo methods) and optimization (variational inference) [30, 36]. In the latter, we introduce a family of surrogate (or, variational) distributions *q*(**Θ**) and vary *q*(**Θ**) so as to maximize the evidence lower bound (ELBO)

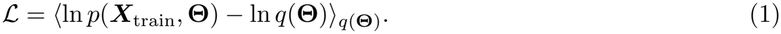

Notice that the equality of the bound *p*(***X***_train_) ≥ *L* is attained at the posterior probability distribution: *q*(**Θ**) = *p*(**Θ**|***X***_train_). In fixed-form variational inference, the functional form of *q*_**Λ**_(**Θ**) is specified beforehand (as opposed to free-form VI), and the variational parameters **Λ** are adjusted to maximize Eq (1). Finally, often the latent states **Θ** can be partitioned into local variables, with a patient/record index *i* = 1, …, *m* (such as the hidden units ***h***^(*i*)^ as described in the next section), and global variables, without a patient/record index *i* (such as the weights ***w***_*jk*_ as described in the next section). Notice that the number of local model parameters ***h***^(*i*)^ grows when the number of patients *m* increases. Instead of allocating separate variational parameters for each patient, with fixed-form amortized variational inference we use a neural network to predict the variational parameters of the model’s local parameters by using the corresponding observed data ***x***. In this way, the number of variational parameters stays fixed irrespective of the size of the training dataset.

### Generative model

We will now briefly specify the generative model. Let the dataset consist of *i* = 1, …, *m* training examples of *j* = 1, …, *J* multinomial channels each, with *n*_*j*_ features per channel. In other words, the dataset is composed of *J* tabular blocks 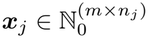 with *m* patients along the rows and multinomial categories along the columns. In our study (below, Results), we will have one channel *j* for each chronic condition and set *n*_*j*_ = 2 to represent the presence or absence of each chronic condition (Bernoulli observations). Let *k* = 1, …, *K* denote the clusters in the dataset. A dataset is generated as follows (Fig 1):

- Draw hyperparameter *c* ∼ Gam(*e*_0_, *f*_0_) with shape *e*_0_ and rate *f*_0_.
- Draw hyperparameter ***r*** ∼ Dir(**1***γ*_0_*/K*) with scale *γ*_0_.
- For patient *i* = 1, …, *m*:
  – Sample hidden units ***h***^(*i*)^ ∼ Dir(*c****r***).
- For each cluster *k* = 1, …, *K*:
  – Sample weights ***w***_*jk*_ ∼ Dir(***η***_*jk*_), one for each channel *j* = 1, …, *J*.
- For multinomial *j* = 1, …, *J* and item 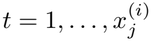
  – Choose a component 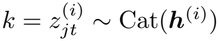 .
  – Draw an item 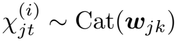 .

**Fig 1.**
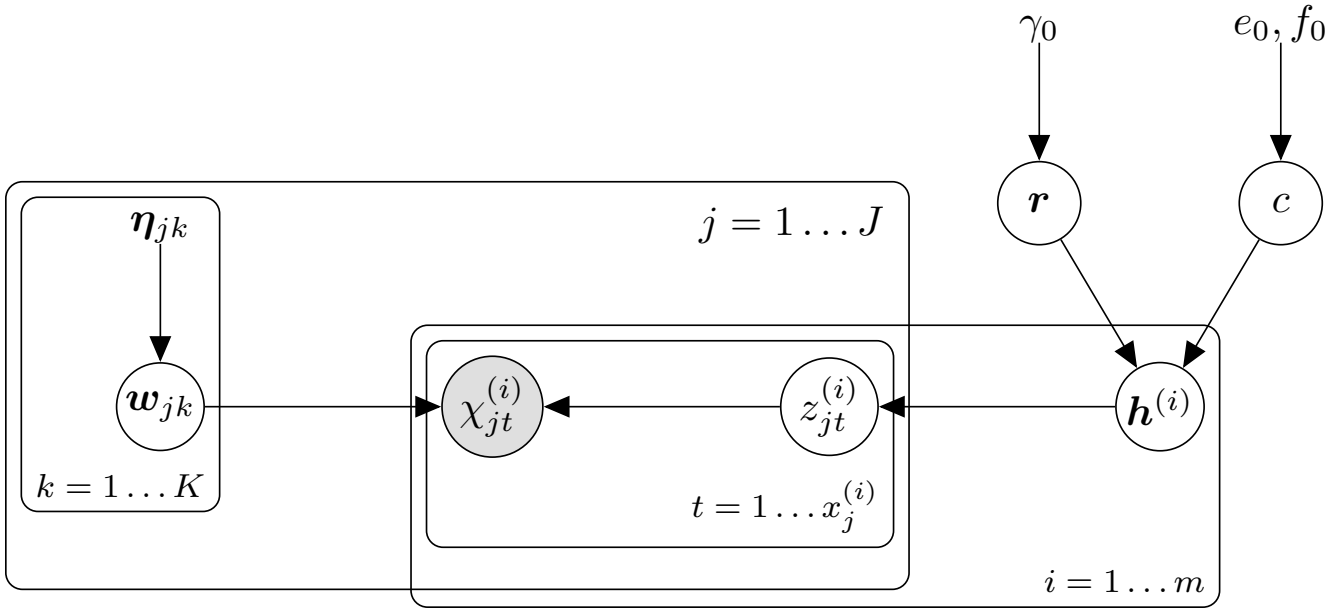
Generative probabilistic graphical model in plate notation. A generative probabilistic machine learning model to soft cluster multiple modalities of discrete (i.e., multinomial) observations, represented using plate notation. Open circles indicate latent variables, the shaded node indicates observed data, and arrows mark conditional dependencies. Nodes without a circle are hyperparameters. The index *i* refers to patients, *k* to individual clusters, *j* to different multinomial modalities/channels, and *t* indexes individual draws from a multinomial distribution.

where Dir, Gam, and Cat denote the Dirichlet, shape-rate gamma, and categorical distribution, respectively. Here, ***η***_*jk*_, *e*_0_, *f*_0_, and *γ*_0_ are the (hyper)parameters of the priors on the weights ***w***_*jk*_, the concentration scale *c*, and distribution ***r***, respectively. We denote the number of multinomial draws in channel *j* of patient *i* by 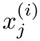 . This completes the specification of the model.

### Optimization objective

For compactness, we will henceforth use the multinomial representation 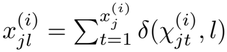 of the data and denote ***H*** = [***h***^(1)^, …, ***h***^(*m*)^]^⊺^ and ***W***_*j*_ = [***w***_*j*1_, …, ***w***_*jK*_]^⊺^. We choose the following factorized surrogate (variational) distribution:

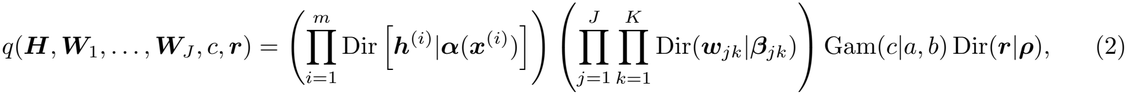

where ***α***(***x***) is an inference neural network that predicts the (local) concentration parameters of the hidden unit posterior by using the observation ***x*** as input. In addition to the parameters of the inference network, *a, b*, ***ρ***, and ***β***_*jk*_ are additional (positive) adjustable parameters that are updated during optimization.

We parameterize the variational concentration parameters to match the total concentration of the exact Dirichlet-multinomial posterior. Specifically, for each patient *i* with total observation count 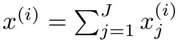, the inference network ***f***_MLP_(***x***^(*i*)^) ∈ R^*K*^ outputs logits that allocate the observed counts across clusters:

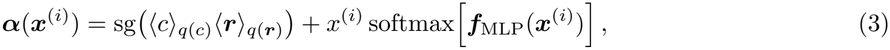

where 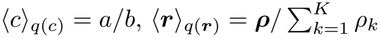, and sg(·) denotes the stop-gradient operator. At the exact optimum *∂L/∂****α*** = **0**, the indirect gradient vanishes; stopping the gradient away from the optimum ensures that *c* and ***r*** are updated solely through the top-layer KL terms rather than compensating for the MLP. Similarly, letting 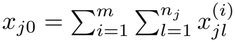 denote the total count in channel *j*, we parameterize the emission concentrations via unconstrained parameters ***γ*** ∈ R^*K*^ and ***ξ***_*jk*_ ∈ 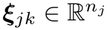 as

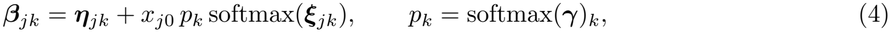

so that 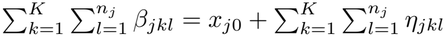 by construction.

As we show in S1 Appendix., plugging in the surrogate distribution [cf. Eq (1)] leads to the ELBO:

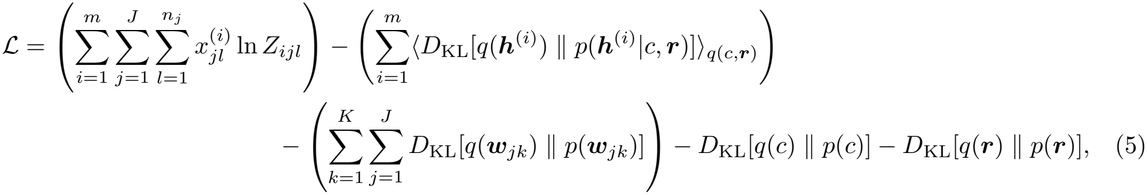

where 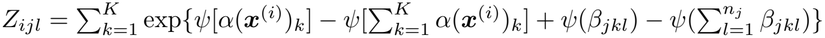 is a partition function in terms of the digamma function *ψ*(*x*). To the best of our knowledge, the term ⟨*D*_KL_[*q*(***h***^(*i*)^) ∥ *p*(***h***^(*i*)^|*c****r***)]⟩_*q*(*c*,***r***)_ in Eq (5) cannot be worked out analytically. For these terms, we rely on Monte Carlo estimates using the control variates technique as described in Paisley *et al*. [37] combined with the implicit reparameterization technique for gamma and Dirichlet distributions ([35]; details in S1 Appendix). The negative loss is now expressed in terms that can be optimized with standard gradient-based optimizers. In our implementation, we divide *L/m* and replace sums over patients by mini-batches of size *m*^*′*^, that is, 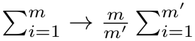 .

### Hyperparameters and training procedure

Instead of a fully data-driven analysis, we aimed to demonstrate the inclusion of prior scientific evidence into the model. To this end, we selected *K* = 6 clusters based on a previous cluster analysis conducted using data from a similar patient care setting [38]. In addition to a minimally informative *Minimal chronic diseases* cluster, we derived the prior probability distribution for the five other profiles reported in a systematic review of multimorbidity in Asia [39]. Briefly, we set the probability of getting a disease to *p* = 3*/*82 to set the *a priori* expectation to 3 chronic diseases; the probability of not getting that disease was set to 79*/*82. Chronic conditions listed in the ‘Diseases included’ column of Table 4 of Rajoo *et al*. [39] were 10-fold up-weighted in the appropriate cluster, while those in the ‘Diseases excluded’ column were 10-fold down-weighted. The total number of expected chronic diseases was then re-normalized to three. The prior concentrations ***η*** were set to the corresponding probabilities and scaled with a pseudo-count of two (i.e., weakly informative). The strength of the model’s reliance on these prior findings can be modulated by adjusting this scaling; higher pseudo-counts increase the relative weight of the prior evidence over the training data. An additional *Minimal chronic diseases* cluster was included with all probabilities of getting a disease set to *p* = 1*/*164 (an *a priori* expectation of 1*/*2 a chronic condition uniformly across the 82 diseases). Again, for both cases we scaled the probabilities with a pseudo-count of two.

For the top-layer hyperpriors, we allocated one prior pseudo-count per patient per cluster by scaling the parameters with the training cohort size *m*: *e*_0_ = *mK, f*_0_ = *m*, and *γ*_0_ = *mK*, which sets the prior expectation ⟨*c*⟩ = *e*_0_*/f*_0_ = *K*.

For the inference network ***f***_MLP_(***x***), we used a two-layer MLP with 64 hidden units per layer and rectified linear unit activations, whose linear output feeds into Eq (3). In addition to *L*, we monitored perplexity

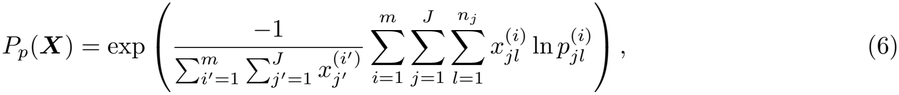

during training. We optimized all parameters for 400 epochs using Adam with a batch size of *m*^*′*^ = 256, a learning rate of 10^*−*2^, and 32 Monte Carlo particles for the control-variate estimate. Code was implemented using JAX and Flax [40, 41].

### Cohort selection

We retrieved all adult patients (≥ 18 years) who received clinical care during the index period (January 1, 2022 to December 31, 2024) in a tertiary (academic) hospital in the northern Netherlands. From those, we selected patients with ≥ 3 diagnoses based on diagnosis treatment combinations (DBC, a Dutch coding scheme). This threshold was chosen as our focus is on high healthcare utilizers. The objection registry was consulted, ensuring that patients who opted out for re-use of medical data for scientific research were excluded. After excluding patients who died before the end of the index period, *m* = 35,718 cases remained for analysis.

This retrospective study of hospital administration data fell outside the scope of the Dutch Medical Research Involving Human Subjects Act (WMO) and was approved by the Central Ethics Review Board non-WMO studies of the University Medical Centre Groningen (CTc UMCG; Research Register number 202000861) under the UMCG non-WMO Framework Regulation. Because the study used pseudonymized routine care data under this non-WMO framework, individual informed consent was not required; patient identifiers were checked against the UMCG objection registry and patients who objected to the reuse of medical data for scientific research were excluded. Pseudonymized administrative extracts were provided for analysis on 18 November 2025. The analysing author worked only with these pseudonymized files and did not have access to directly identifying information during or after data collection.

### Data extraction

Anonymized administrative data were extracted from the hospital’s database, and included billed care units (used for insurance claims) and corresponding disease diagnosis codes based on the International Classification of Diseases, Tenth Revision (ICD-10). Administrative data were then matched with patient-level data, including sex, height, weight, and age. Due to the nature of registration, availability of administrative data on psychiatric diseases was limited. Data on care delivered (and billed) elsewhere (such as primary or secondary care) were unavailable. Patients were randomly partitioned into training (90%) and test (10%) sets.

### Feature choices

Wei *et al*. [42] definitions were used to map the ICD-10 codes to 93 chronic diseases (out of 94; ‘benign prostatic hyperplasia’ was excluded since procedure codes were unavailable in our dataset) which span 14 broad categories. After mapping, all records were pooled marking their presence during the index period (irrespective of inpatient or outpatient care). Chronic diseases with fewer than 10 observations in the entire (train and test) dataset were excluded (11/93 chronic diseases). The remainder (binary indicators for 82 chronic diseases) were used as input to train the model.

Body-mass index (BMI), age, and sex were used for *post hoc* description, with BMI classified according to World Health Organization (WHO) guidelines [43, 44]: underweight (*<* 18.5), normal ([18.5, 25)), overweight ([25, 30)), obesity-CI ([30, 35)), obesity-CII ([35, 40)), and obesity-CIII (≥ 40). Age was grouped into *<* 45 years, [45, 65) years, [65, 85] years, and *>* 85 years old following Zhu *et al*. [45]. Demographics were linked to clusters by frequentist linear regression after inverse-quantile normal transformations of the cluster loadings (S2 Table).

## Results

In total, we included 415,049 administration records covering 35,718 patients. Patients were on average 56 years old, with slightly more women than men (19,013 female versus 16,704 male, Table 1). The majority of patients were overweight or obese (18,264 cases, 51.1%). From the cases where no BMI information was recorded (3,452, or 9.7% of total), most had not been admitted during the index period (2,991 out of 3,452 incomplete cases, 86.6%). The demographics of the test set were representative of the train split.

**Table 1.** Characteristics of patients receiving care for ≥ 3 diagnoses between 2022 and 2024 in a tertiary academic setting in the northern Netherlands.

| **Characteristic** | **Category** | **Train** | **Test** | **Total** |
|---|---|---|---|---|
| *m* | — | 32,146 | 3,572 | 35,718 |
| Age (years), *μ* (*σ*) | — | 56.1 (18.4) | 56.3 (18.5) | 56.1 (18.4) |
| Sex, *m* (%) | Female | 17,103 (53.2) | 1,910 (53.5) | 19,013 (53.2) |
|  | Male | 15,042 (46.8) | 1,662 (46.5) | 16,704 (46.8) |
|  | Missing | 1 (0.0) | 0 (0.0) | 1 (0.0) |
| BMI, *m* (%) | Underweight | 1,420 (4.4) | 178 (5.0) | 1,598 (4.5) |
|  | Normal | 11,156 (34.7) | 1,248 (34.9) | 12,404 (34.7) |
|  | Overweight | 9,900 (30.8) | 1,115 (31.2) | 11,015 (30.8) |
|  | Obesity CI | 4,467 (13.9) | 489 (13.7) | 4,956 (13.9) |
|  | Obesity CII | 1,454 (4.5) | 161 (4.5) | 1,615 (4.5) |
|  | Obesity CIII | 617 (1.9) | 61 (1.7) | 678 (1.9) |
|  | Missing | 3,132 (9.7) | 320 (9.0) | 3,452 (9.7) |

Abbreviations: BMI, body-mass index; *μ*, mean; *σ*, standard deviation.

Repeated model training with *K* = 6 clusters describing 82 chronic conditions (spanning 14 broad disease categories) showed that the clusters remained sensitive to initialization, as different replicates led to slight differences in clusters. In recognition of this uncertainty, we present posterior uncertainty using samples pooled from four independent runs (specifically, the top 4 out of 64 completed runs ranked by training ELBO). The posterior average of the six profiles from these four runs clustered with a silhouette score of 0.59 (using Jensen-Shannon as a probability distance measure applied to each Bernoulli observation), indicating good agreement across runs.

Evaluating predictive performance on the held-out test cohort (3,572 patients) by splitting each patient’s disease observations 50:50 into inference and target channels, the pooled ensemble of four runs slightly outperformed the best individual run (1.0680 versus 1.0681 test perplexity). The model was slightly more accurate on unseen data of women than men (1.0655 versus 1.0709 test perplexity, *p* = 0.033, two-sided permutation test). Compared against the 45–65 age bracket (1.0699), the model performed better on test-set patients aged *<* 45 (1.0467, *p <* 0.001), slightly worse on those aged 65–85 (1.0824, *p <* 0.001), and similarly on patients aged *>* 85 years (1.0821, *p* = 0.120).

As summarized in Fig 2 (and with a full listing at the level of individual chronic disease in S1 Fig), our six patterns in order of loading comprise a group with minimal chronic diseases, a set of cancers, a group with cardiovascular-kidney-metabolic syndrome (with the involvement of the brain coming exclusively from cerebrovascular disease and stroke), a degenerative diseases cluster involving musculoskeletal, eye, and brain diseases, a *Digestive & genitourinary* group involving chiefly gastrointestinal diseases, and finally a cluster with cardiorespiratory problems.

**Fig 2.**
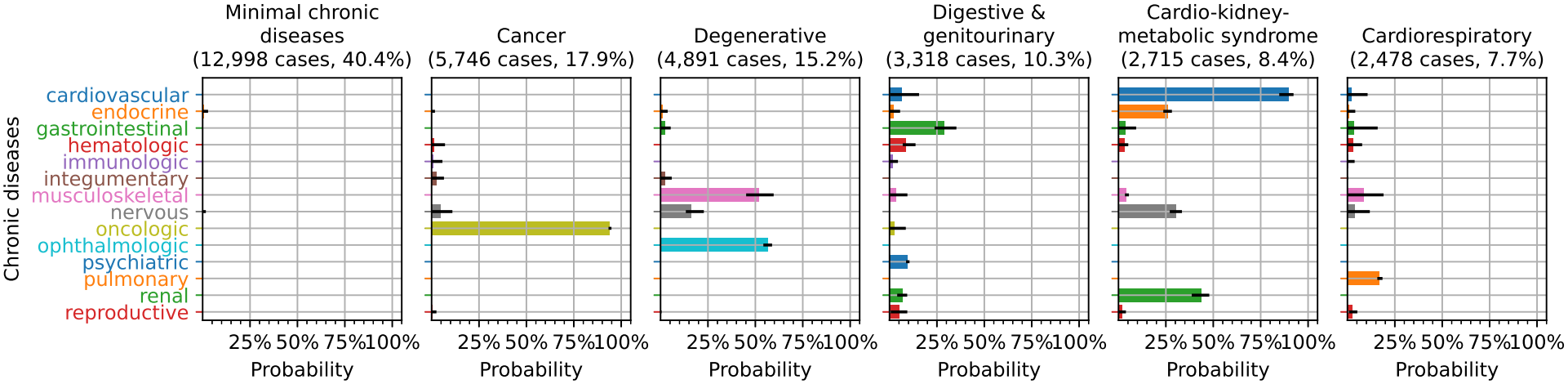
Category-level disease probabilities across the six inferred multimorbidity clusters. Analysis of administration data of patients with ≥ 3 diagnoses in three years (*m* = 32,146 cases). Bars in each panel indicate the category presence probability *w*_*Gk*_ = 1 − ∏_*j∈G*_ *w*_*jk*1_ of having at least one chronic condition within category *G* (grouped following Wei *et al*. [42]) in a 3-year period for cluster *k*, where *w*_*jk*1_ (*w*_*jk*2_ = 1 − *w*_*jk*1_) denotes the probability that chronic disease *j* is absent (present). Five prior profiles follow the patterns in Rajoo *et al*. [39], Table 4. The prevalence of each chronic disease cluster was determined by assigning patients to the cluster with the highest posterior average. Bars and error bars indicate the mean and 95% credible interval, respectively, of the posterior distribution within each cluster.

### Ablation study

For a fair comparison across models, hold-out perplexity was computed from the predictive probability *p*(***x***^(*i*),*B*^ | ***x***^(*i*),*A*^) of each patient’s held-out channels *B* given the observed channels *A*, marginalizing out the latent variables inferred from *A* alone (summing over class responsibilities for LCA, and averaging over posterior draws of ***h***^(*i*)^ and ***W*** for the belief networks). To disentangle the contributions of the literature prior, the ***r*** and *c* hyperpriors, and the amortizing inference network, we evaluated model variants across training cohort sizes *m* ∈ {16, 32, …, 32 146} on a 50:50 within-patient hold-out split (Fig 3). In small cohorts (*m* = 16), the literature-informed belief network achieved a hold-out perplexity of 1.0787, outperforming the uniform-prior belief network (1.2016), the single-cluster (i.e., *K* = 1) baseline (1.1669), and latent class analysis (1.8335, peaking at 2.2599 at *m* = 32), with all variants converging to 1.0665–1.0679 at the full training cohort (*m* = 32,146). Across cohort sizes, maximum-likelihood LCA attains the lowest training perplexity (Fig 3A) by overfitting small cohorts before converging as *m* grows, whereas the Bayesian variants initially underfit the training split due to prior regularization and steadily improve with sample size. Including the ***r*** and *c* hyperpriors yielded a small, consistent improvement over a fixed uniform Dirichlet prior on ***h***^(*i*)^ under the literature prior (1.0787 versus 1.0792 at *m* = 16; 1.0674 versus 1.0676 at *m* = 32,146) and substantially reduced small-sample overfitting under a uniform emission prior (1.2016 versus 1.2360 for the unamortized flat model at *m* = 16). Finally, comparing the amortized model against its unamortized per-patient counterpart under the literature prior revealed a negligible amortization gap across all sample sizes (hold-out perplexity 1.0792 versus 1.0792 at *m* = 16, and 1.0676 versus 1.0676 at *m* = 32,146; training perplexity 1.0560 versus 1.0559 at *m* = 32,146).

**Fig 3.**
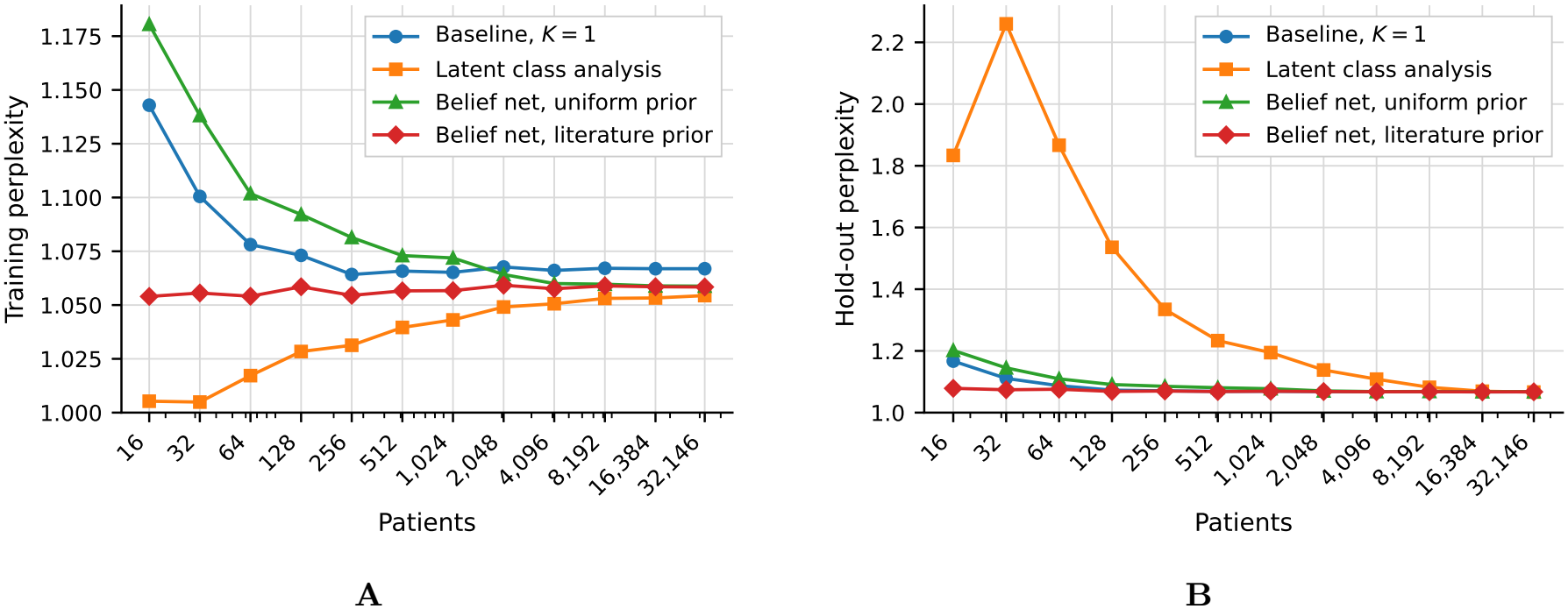
Training and hold-out perplexity across training cohort sizes. Training (A) and hold-out (B) perplexity as a function of training cohort size *m*, evaluated by randomly splitting each patient’s 82 disease observations 50:50 into training and hold-out channels. In small cohorts (*m* ≤ 128), latent class analysis (LCA) memorizes the training channels (A) and severely overfits on hold-out (B), whereas the literature-derived prior stabilizes generalization across all sample sizes.

### Prior strength as a dial

Setting 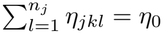 for all channels *j* and clusters *k*, the shared Dirichlet pseudo-count *η*_0_ acts as a continuous dial between literature-anchored and data-driven clustering, turning over once the cohort size *m* exceeds *η*_0_ (Fig 4). With a stronger prior (*η*_0_ = 128), the inferred profiles remain anchored to the systematic review in small cohorts (*m* ≤ 128)—preserving the literature-defined *Mental health* cluster despite sparse psychiatric records—before transitioning at *m* = 2,048 and converging to the data-driven profiles at *m* = 32,146. At moderate prior strength (*η*_0_ = 16), this transition occurs earlier: profiles stay close to the literature at *m* = 16, interpolate halfway at *m* = 128, and match the weakly informative regime from *m* = 2,048 onward. Conversely, with the default weakly informative prior (*η*_0_ = 2), local hospital data begin reshaping the clusters already at *m* = 16–128, shifting the *Mental health* prior toward the locally observed *Digestive & genitourinary* profile and sharpening the *Minimal chronic diseases* cluster around low-burden patients as *m* grows.

**Fig 4.**
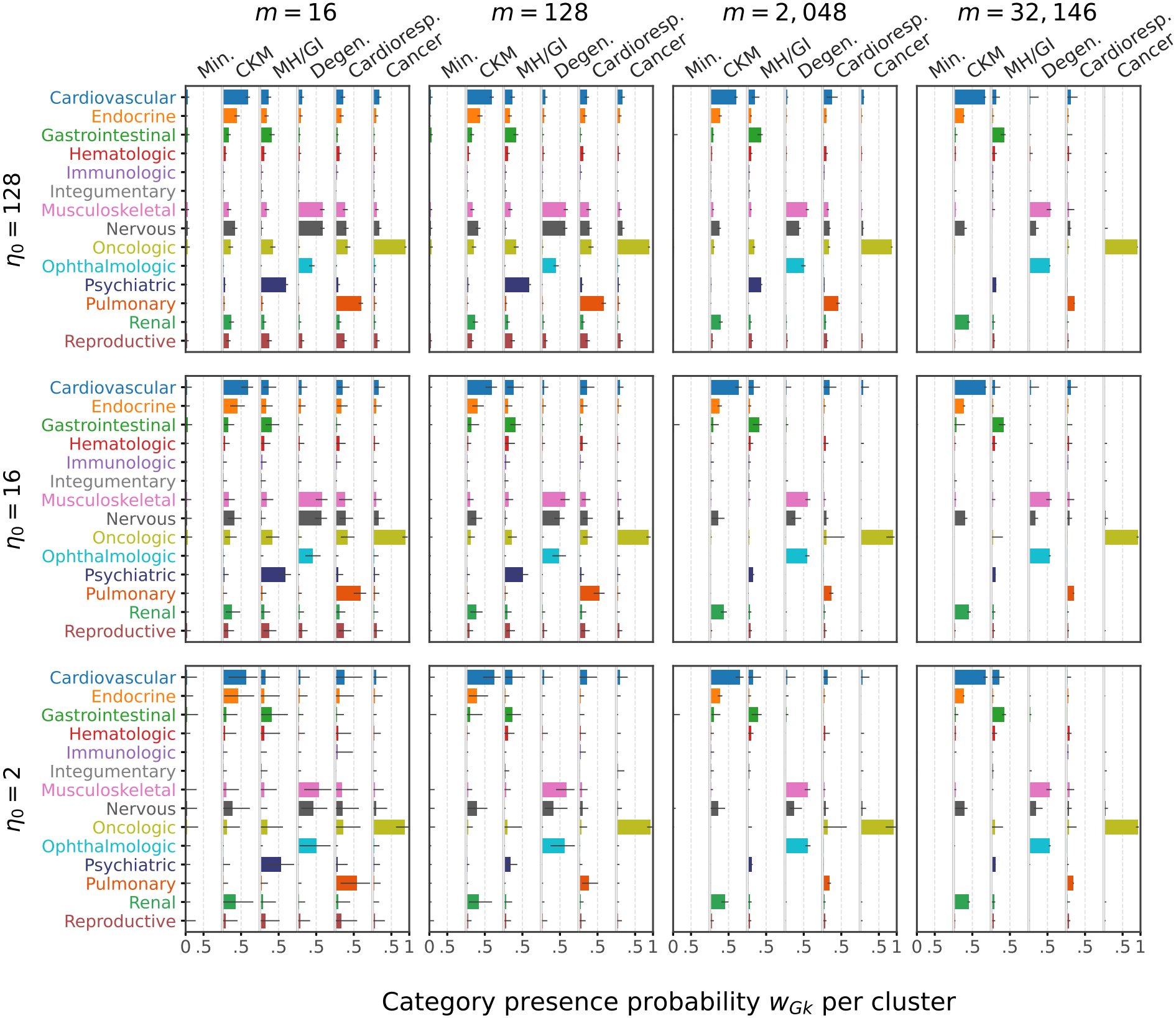
Effect of prior strength and cohort size on inferred category presence probabilities. Effect of prior strength *η*_0_ ∈ {128, 16, 2} (rows, top to bottom) and cohort size *m* ∈ {16, 128, 2 048, 32 146} (columns) on the inferred category presence probabilities *w*_*Gk*_ across the six clusters, trained on all observed diagnoses per patient (pooled over the top 10 runs by training ELBO per cell; error bars denote 95% credible intervals). Abbreviations: Min., Minimal chronic diseases; CKM, Cardiovascular-kidney-metabolic syndrome; MH/GI, Mental health / Digestive & genitourinary; Degen., Degenerative diseases; Cardioresp., Cardiorespiratory (Pulmonary in the literature prior).

### Demographics & prevalence

Most patients softly clustered on multiple profiles (Fig 5A). After excluding one case from the training set with missing sex information, we did a complete case analysis of demographics (sample size: 32,145 patients) with cluster loading (Fig 5B).

**Fig 5.**
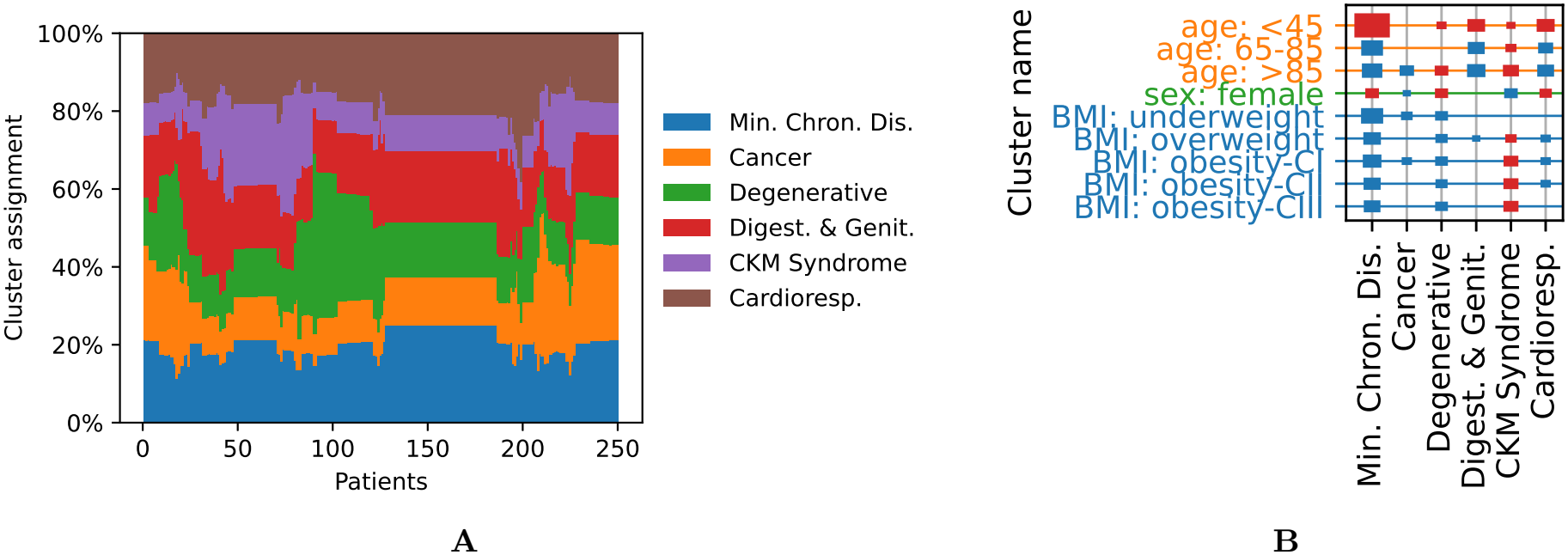
Cluster assignments of patients and their corresponding demographics. A: Posterior average of the cluster loadings ***h***^(*i*)^ (*y*-axis) of a subset of *i* = 1, …, 250 patients (*x*-axis). Patients have been sorted by solving the travelling salesman problem on the Jensen-Shannon distance. B: Association between demographics and cluster loading. The size of the red (blue) square scales 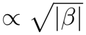 with multivariate linear regression slope and marks a positive (negative) statistical association (*t*-test, *m* = 32,145 cases). Body mass index (BMI) was classified according to WHO cut-off points. Abbreviations: CKM, cardiovascular-kidney-metabolic; Digest. & Genit., Digestive & genitourinary; Min. Chron. Dis., Minimal chronic diseases.

The *Degenerative* and *Cardiorespiratory* clusters were linked to the female sex, whereas the *CKM syndrome* and *Cancer* patterns were associated with men; the *Digestive & genitourinary* cluster showed no significant sex association (*p* = 0.70). Profiles involving cardiometabolic and musculoskeletal disease were more prevalent in older populations, whereas *Digestive & genitourinary* and *Cardiorespiratory* were enriched in younger patients (*<* 45 years). In addition to advanced age and male sex, the *CKM syndrome* cluster was strongly linked to increasing levels of obesity. We found that the *Minimal chronic diseases* group was enriched for women and patients aged *<* 45 years. Under hard assignment of each patient to their most likely cluster, the *Minimal chronic diseases* profile remained the most prevalent (12,998 cases, 40.4%), followed by *Cancer* (5,746 cases, 17.9%), *Degenerative* (4,891 cases, 15.2%), *Digestive & genitourinary* (3,318 cases, 10.3%), *CKM syndrome* (2,715 cases, 8.4%), and *Cardiorespiratory* (2,478 cases, 7.7%) (Fig 2).

## Discussion

We have introduced a scalable Bayesian ‘glass box’ method to identify multimorbidity patterns from hospital data, while incorporating prior scientific evidence from systematic reviews through an informed prior, improving robustness and interpretability.

Our method generalizes the multinomial belief network of Donker *et al*. [22] to multiple multinomial observations, restricts the depth to one layer, and uses fixed-form amortized variational inference instead of

MCMC. A feature of the method is that it combines the strengths of fuzzy *c*-means, by soft clustering data points, while being more appropriate for categorical observations, similar to latent class analysis, the current method of choice in the multimorbidity field [14].

All identified clusters largely recapitulate known multimorbidity patterns [12, 14, 39, 46, 47]. Unlike in previous work, no clear mental health cluster was found, which was expected given the limited psychiatric administration records in our dataset. Instead of a mental health cluster, we discovered a profile (that we called *Digestive & genitourinary*) that had a large probability of chronic gastrointestinal diseases and only a small amount of psychiatric involvement.

*Post hoc* analysis largely recapitulates known relations. For instance, in line with a previous report, the degenerative diseases cluster was linked to the female sex, while the cardiovascular pattern was more common in men [46]. Higher prevalence of cardiometabolic and musculoskeletal disease in older populations was also described before [46]. Further, the CKM profile was largely consistent with reports on CKM syndrome [33, 48]. We speculate that the enrichment of women and patients aged *<* 45 years in the *Minimal chronic diseases* cluster may partly be due to pregnant women contributing to this cluster. Clinically, these six clusters provide an actionable stratification to reorganize fragmented, single-disease outpatient visits into coordinated multidisciplinary care pathways for high-loading patients (e.g., in the *CKM syndrome* or *Degenerative* profiles).

As pointed out by Papamarkou *et al*. [17], uncertainty quantification and the inclusion of scientific data in models have been neglected by the AI community. Here we have attempted to address these points, and provide a concrete example demonstrating the inclusion of findings from a systematic review as part of the prior distribution for the clusters, which goes beyond related work [49]. We hope that these developments can help mitigate the widely reported difficulties in replicating multimorbidity clusters [12–16], and aid the identification and analysis of small but important patient subgroups.

Since we trained a neural inference network, soft clustering of new patients (i.e., test-time inference) can be done without re-training the algorithm, which is convenient in a deployment setting. A potential application is that the neural network, combined with the identified clusters, can be repurposed as a prediction algorithm for future chronic care utilization at different levels of coarseness: from fine-grained prediction of individual chronic diseases, prediction at the 14 disease-category level, up to the presence of *any* of the 82 chronic diseases. An implicit assumption needed to turn this unsupervised learning model into a classification algorithm is that patients remain in the same cluster during the forecasted time period. For short time frames this is justified, as shown by Dong *et al*. [50], who found that within a two-year time frame, *>* 90% of individuals remain in the same multimorbidity cluster. While an inference network can in principle degrade performance relative to standard mean-field inference due to a more restrictive variational family (the ‘amortization gap’ [51]), our ablation study showed that with the exact-form concentration parameterization this gap was negligible across all cohort sizes.

### Limitations

While the model described here has a two-level hierarchy (Fig 1) to account for overdispersion of the hidden units ***h***, it only clusters data at a single layer (unlike, e.g., Donker *et al*. [22] and Duan *et al*. [21]). This is not only a technical limitation, but also of practical concern for human interpretability. Namely, as a dataset grows in size, the model will want to consume more clusters by splitting up existing clusters into (sum-of-parts) subclusters as a way to achieve more sparseness and simultaneously explain more variation in the dataset, which has been empirically observed e.g. in cancer mutation analyses [52–54]. Deeper layers can recombine the subclusters into (a smaller number of) hierarchical clusters. This hierarchy allows researchers to inspect and interpret a few broad categories rather than attempting to synthesize dozens of granular sub-profiles simultaneously.

Socioeconomic status and ethnicity are widely recognized as determinants of health outcomes in multimorbidity [8, 46]. Important explanatory information such as occupation, lifestyle, and behavioral factors, e.g., alcohol consumption and smoking [46], were unavailable for analysis. Other information, such as ethnicity, was available but deliberately withheld from the scientific research team. As a result, we were unable to identify and correct for systematic differences in accuracy related to ethnicity (which are expected, given the low expected coverage in the training set). In view of its potential application as a prediction algorithm, we caution against generalizing these findings to non-Western migrant populations. The patient population in the northern Netherlands remains ethnically homogeneous, with non-Western migrants significantly underrepresented compared to national averages [55]. Consequently, the model may lack accuracy for predicting care needs in diverse populations, risking the inadvertent perpetuation of healthcare disparities.

## Data Availability

Individual-level hospital data cannot be shared publicly due to privacy restrictions (UMCG Research Register 202000861, non-WMO). Access requests may be directed to UMCG Research Support (\texttt{}), subject to institutional review and a data-use agreement.

## Code and data availability

Individual-level hospital data cannot be shared publicly due to privacy restrictions (UMCG Research Register 202000861, non-WMO). Access requests may be directed to UMCG Research Support, subject to institutional review and a data-use agreement. Code and anonymized notebooks are available at https://github.com/hylkedonker/multimorbidity-belief-networks.

## Author contributions

**H. C. Donker** Conceptualization; Methodology; Software; Formal Analysis; Investigation; Data Curation; Validation; Visualization; Writing – Original Draft Preparation; Writing – Review & Editing.

**D. Neijzen** Writing – Review & Editing.

**C. S. van der Hilst** Resources; Data Curation; Writing – Review & Editing.

**T. J.-J. Hoogstins** Resources; Data Curation; Writing – Review & Editing.

**P. Jeurissen** Writing – Review & Editing.

**M. F. C. de Jong** Writing – Review & Editing.

**M. J. A. van Leusen** Writing – Review & Editing.

**B. C. van Munster** Funding Acquisition; Supervision; Writing – Review & Editing.

**G. A. Lunter** Supervision; Writing – Review & Editing.

## Supporting information

**S1 Fig.**

**Fig 6.**
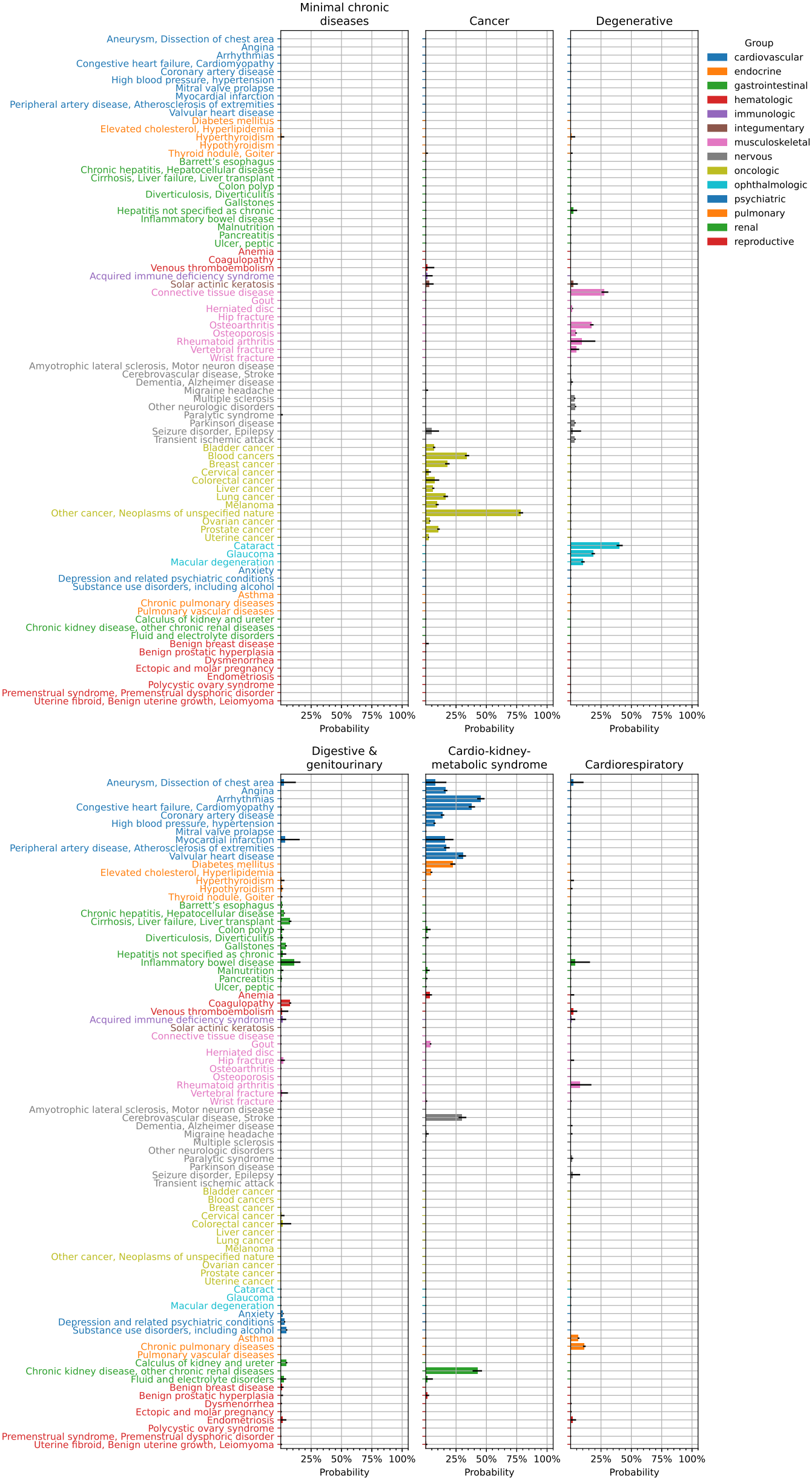
Six clusters of chronic diseases across 82 chronic conditions spanning 14 disease groups. The figure shows per group the probability of having a chronic disease in a three-year time period. Bars and error bars indicate the mean and 95% credible interval, respectively, of the posterior distribution.

**Table 2.** Demographic associations with cluster loadings. Coefficient (95% CI) above the two-sided *p*-value. Inverse-quantile-normal cluster loadings, *m* = 32,145. Reference: age [45, 65) years, male, normal BMI.

| Variable | Category | Minimal | Cancer | Degenerative | Digestive | CKM | Cardiorespiratory |
|---|---|---|---|---|---|---|---|
| Intercept |  | 1.08 (1.01, 1.14)<br>8.7 · 10<sup>−221</sup> | 0.03 (0.00, 0.05)<br>0.045 | −0.05 (−0.07, −0.02)<br>4.4 · 10<sup>−4</sup> | 0.04 (0.02, 0.07)<br>0.0017 | −0.05 (−0.08, −0.03)<br>6.8 · 10<sup>−5</sup> | −0.05 (−0.08, −0.03)<br>1.6 · 10<sup>−5</sup> |
| Age | < 45 | 1.74 (1.66, 1.81)<br>< 0.001 | 0.03 (0.00, 0.06)<br>0.044 | 0.08 (0.05, 0.11)<br>3.8 · 10<sup>−8</sup> | 0.36 (0.33, 0.38)<br>4.4 · 10<sup>−138</sup> | 0.06 (0.03, 0.09)<br>3.4 · 10<sup>−5</sup> | 0.37 (0.34, 0.40)<br>1.2 · 10<sup>−151</sup> |
|  | 65–85 | −0.58 (−0.65, −0.51)<br>5.3 · 10<sup>−65</sup> | 0.01 (−0.02, 0.03)<br>0.69 | 0.03 (0.00, 0.06)<br>0.030 | −0.32 (−0.35, −0.29)<br>9.9 · 10<sup>−134</sup> | 0.11 (0.08, 0.13)<br>4.9 · 10<sup>−15</sup> | −0.24 (−0.26, −0.21)<br>1.1 · 10<sup>−76</sup> |
|  | > 85 | −0.50 (−0.68, −0.32)<br>5.4 · 10<sup>−8</sup> | −0.21 (−0.28, −0.14)<br>3.7 · 10<sup>−9</sup> | 0.18 (0.11, 0.25)<br>4.1 · 10<sup>−7</sup> | −0.39 (−0.45, −0.32)<br>2.7 · 10<sup>−28</sup> | 0.28 (0.21, 0.35)<br>2.3 · 10<sup>−14</sup> | −0.31 (−0.38, −0.25)<br>1.1 · 10<sup>−19</sup> |
| Sex | Female | 0.18 (0.13, 0.24)<br>1.1 · 10<sup>−10</sup> | −0.04 (−0.07, −0.02)<br>1.1 · 10<sup>−4</sup> | 0.17 (0.15, 0.19)<br>1.5 · 10<sup>−49</sup> | 0.00 (−0.03, 0.02)<br>0.70 | −0.18 (−0.20, −0.16)<br>7.2 · 10<sup>−58</sup> | 0.14 (0.12, 0.16)<br>5.0 · 10<sup>−40</sup> |
| BMI | Underweight | −0.60 (−0.74, −0.46)<br>1.5 · 10<sup>−17</sup> | −0.12 (−0.18, −0.07)<br>1.3 · 10<sup>−5</sup> | −0.16 (−0.21, −0.10)<br>1.1 · 10<sup>−8</sup> | 0.04 (−0.01, 0.09)<br>0.15 | 0.07 (0.02, 0.12)<br>0.012 | 0.00 (−0.05, 0.05)<br>0.91 |
|  | Overweight | −0.35 (−0.41, −0.28)<br>1.3 · 10<sup>−25</sup> | 0.02 (−0.01, 0.04)<br>0.19 | −0.14 (−0.16, −0.11)<br>1.7 · 10<sup>−26</sup> | −0.04 (−0.07, −0.02)<br>4.0 · 10<sup>−4</sup> | 0.11 (0.09, 0.14)<br>2.9 · 10<sup>−18</sup> | −0.09 (−0.11, −0.06)<br>9.0 · 10<sup>−13</sup> |
|  | Obesity CI | −0.40 (−0.49, −0.32)<br>1.7 · 10<sup>−20</sup> | −0.09 (−0.12, −0.05)<br>3.4 · 10<sup>−7</sup> | −0.15 (−0.19, −0.12)<br>1.3 · 10<sup>−19</sup> | −0.04 (−0.07, −0.01)<br>0.017 | 0.23 (0.19, 0.26)<br>1.0 · 10<sup>−40</sup> | −0.09 (−0.12, −0.06)<br>3.9 · 10<sup>−8</sup> |
|  | Obesity CII | −0.32 (−0.46, −0.19)<br>2.5 · 10<sup>−6</sup> | −0.07 (−0.12, −0.02)<br>0.010 | −0.14 (−0.19, −0.08)<br>6.1 · 10<sup>−7</sup> | −0.02 (−0.07, 0.03)<br>0.44 | 0.24 (0.18, 0.29)<br>4.9 · 10<sup>−18</sup> | −0.09 (−0.14, −0.04)<br>8.4 · 10<sup>−4</sup> |
|  | Obesity CIII | −0.31 (−0.51, −0.10)<br>0.0029 | −0.10 (−0.18, −0.02)<br>0.010 | −0.16 (−0.23, −0.08)<br>1.3 · 10<sup>−4</sup> | −0.03 (−0.11, 0.04)<br>0.41 | 0.24 (0.16, 0.32)<br>5.6 · 10<sup>−9</sup> | −0.07 (−0.14, 0.01)<br>0.085 |
| *R*<sup>2</sup> |  | 0.143 | 0.004 | 0.016 | 0.083 | 0.020 | 0.085 |
| Adjusted *R*<sup>2</sup> |  | 0.143 | 0.003 | 0.016 | 0.083 | 0.019 | 0.085 |

Abbreviations: BMI, body-mass index; CKM, cardio-kidney-metabolic syndrome; Digestive, digestive and genitourinary; Minimal, minimal chronic diseases.

**S2 Table**

## S1 Appendix Evidence lower bound

Denote ***X*** = [***x***^(1)^, …, ***x***^(*m*)^]^⊺^, ***H*** = [***h***^(1)^, …, ***h***^(*m*)^]^⊺^, and ***W***_*j*_ = [***w***_*j*1_, …, ***w***_*jK*_]^⊺^. We start with the following factorized surrogate distributions:

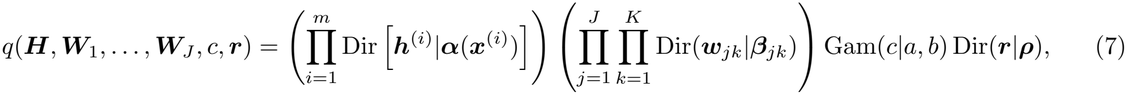

where ***α***(***x***) is an inference network that predicts the concentration parameters of the posterior given observation ***x***. Temporarily introducing the mean-field distribution 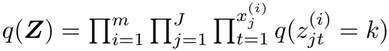 for the latent variables 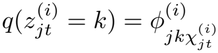, the evidence lower bound becomes

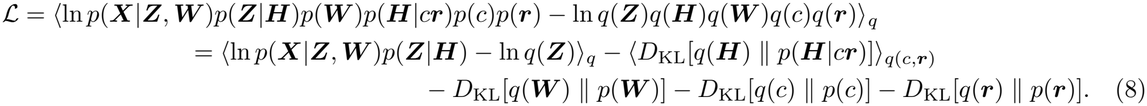

Plugging in the definition 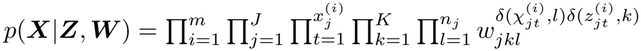 and 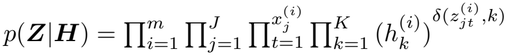 and solving for 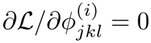 gives 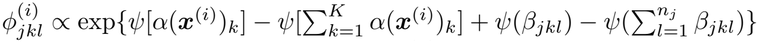, where *ψ*(*x*) is the digamma function. Back-substituting the solution in Eq (8) and cancelling terms gives:

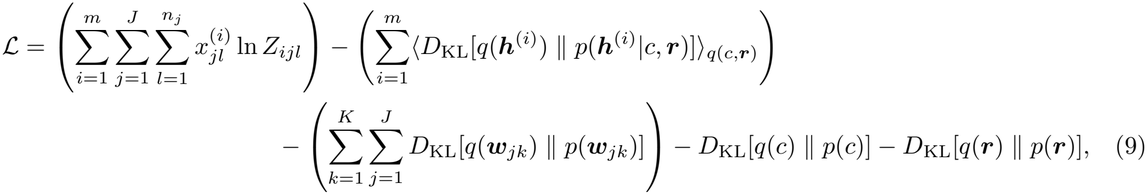

where we recognize 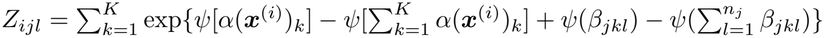 as the partition function of 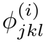 . The KL-divergence of two gamma distributions is known, giving

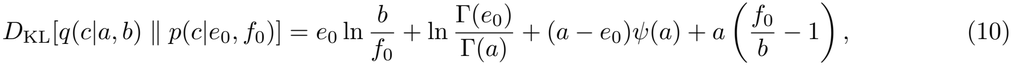

with Γ(*x*) the gamma function. Similarly, the KL-divergence between two Dirichlet distributions is given by:

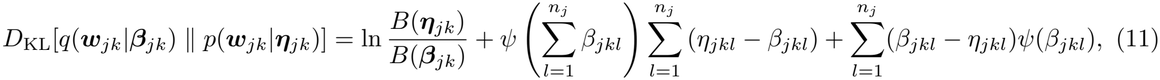

where *B*(***x***) is the beta function. Similar identities hold for the other KL-divergences between two Dirichlet distributions.

Notice that the term ⟨*D*_KL_[*q*(***h***^(*i*)^) ∥ *p*(***h***^(*i*)^|*c****r***)]⟩_*q*(*c*,***r***)_ cannot be worked out analytically (to the best of our knowledge) due to terms of the form ⟨ln *B*(*c****r***)⟩_*q*(*c*,***r***)_. For these terms, we rely on Monte Carlo estimates using the control variates technique as described in Paisley *et al*. [37]. Briefly, the idea behind this variance reduction trick is to replace the Monte Carlo estimate of − ln Γ(*cr*_*k*_) by introducing a similar function *g*_*k*_(*cr*_*k*_) where ⟨*g*_*k*_(*cr*_*k*_)⟩_*q*(*c*,***r***)_ can be worked out analytically. One then replaces 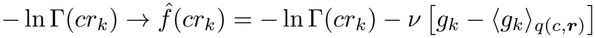 . To this end, denote 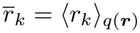 and 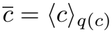 Like in Paisley *et al*. [37], we set *ν* = 1 and choose the following piecewise control variate:

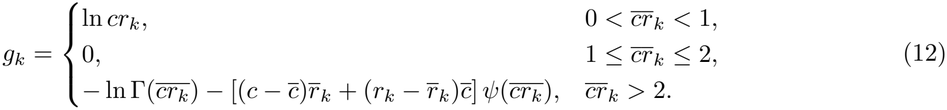

Finally, to take gradients with respect to these Monte Carlo estimates, we rely on the implicit reparameterization technique for gamma and Dirichlet distributions, which are implemented in the samplers of JAX [35, 40].

## Notes

### Competing Interest Statement

The authors have declared no competing interest.

### Author Declarations

This retrospective study of hospital administration data fell outside the scope of the Dutch Medical Research Involving Human Subjects Act (WMO) and was approved by the Central Ethics Review Board non-WMO studies of the University Medical Centre Groningen (CTc UMCG; Research Register number 202000861) under the UMCG non-WMO Framework Regulation.

